# Baseline Liver Dysfunction and Early Biochemical Response Predict Outcomes in Pediatric Autoimmune Hepatitis and Autoimmune Sclerosing Cholangitis: A U.S. Multicenter Study

**DOI:** 10.64898/2026.12.06.26369392

**Authors:** Sakil Kulkarni, Shelley Choudhury, Rebekah Karns, Adith Jagdish Boloor, Pooja Khonde, Stefani Tica, Cyd Castro-Rojas, Leina Alrabadi, Heli Bhatt, Katherine Cheng, Nitika Gupta, Jennifer Halma, Nanda Kerkar, Katelyn Saarela, Emily R. Perito, Alexander Weymann, Jane Weyer, Chris Browner, Shehzad Saeed, James E. Squires, Mary Ayers, Amy E. Taylor, Alexander G. Miethke

## Abstract

**Background:** In adults with autoimmune hepatitis (AIH), baseline disease characteristics and early biochemical response predict outcomes. However, their prognostic significance in pediatric AIH and autoimmune sclerosing cholangitis (ASC) remains unclear.

**Methods:** We analyzed AIH/ASC patients, aged 2–21 years, diagnosed between 2010-20 at nine U.S. pediatric tertiary care centers participating in a retrospective multicenter study. Baseline demographic, clinical, laboratory, and histopathologic data, along with aminotransferase and immunoglobulin G levels at 6 and 12 months, were analyzed. Liver biopsy reports were independently reviewed by two investigators and secondarily assessed using a large language model (LLM). Outcomes included liver events, steroid complications, and treatment resistance. Bootstrap-enhanced least absolute shrinkage and selection operator (boLASSO) identified predictors of outcomes.

**Results:** Among 191 patients, liver events occurred in 14.7%, steroid complications in 32.4%, and treatment resistance in 56.5%. boLASSO identified Black race, serum sodium, lower albumin, and higher international normalized ratio (INR) at diagnosis as predictors of liver events (AUC 0.88). LLM-extracted histopathologic features, including fibrosis stage, did not improve prediction of liver events. Failure to normalize ALT/AST at 6 (AUC 0.68) and 12 months (AUC 0.74) post-diagnosis predicted liver events. Failure to normalize ALT/AST + IgG at 12 months post-diagnosis predicted treatment resistance (AUC 0.71). More stringent ALT/AST normalization thresholds did not provide additional prognostic value.

**Conclusions:** Black race and biochemical markers of liver dysfunction at diagnosis identify pediatric AIH/ASC patients at increased risk of liver events. Failure to normalize transaminases, particularly by 12 months, predicts adverse liver outcomes.

**Lay Language Summary:** This study evaluated factors associated with outcomes in children and young adults with AIH and ASC across nine U.S. centers. We found that blood test results at diagnosis and early treatment response predicted future liver complications, whereas liver biopsy features did not add meaningful prognostic information. These findings may help clinicians identify high-risk patients earlier and optimize treatment and monitoring strategies.

## Introduction

Autoimmune hepatitis (AIH) is a rare immune-mediated liver disease that can progress to liver failure, transplantation, and death. Autoimmune sclerosing cholangitis (ASC), more common in children, combines features of AIH and primary sclerosing cholangitis (PSC), the latter characterized by immune-mediated biliary injury.^1^ Clinical presentation ranges from asymptomatic biochemical abnormalities to acute or chronic liver failure.^2^

Biochemical remission, defined as normalization of AST, ALT, and IgG, is the most widely-accepted marker of treatment success in AIH.^3^ In adults, multiple diverse cohorts, including the International Autoimmune Hepatitis Group retrospective registry, have shown that lack of biochemical remission and presence of cirrhosis at diagnosis are predictors of liver-related transplantation and death.^4-7^ However, the relative contributions of IgG normalization are not well-understood. IgG had insignificant impact on event-free survival in a large multicenter cohort study, while ALT normalization was the primary driving factor in predicting outcomes.^8^ As children represent significantly smaller proportion of the AIH patient population, predictors of adverse outcomes in pediatric onset AIH are less well understood. A single center study from Europe identified higher INR at diagnosis and lack of normalization of ALT and IgG at 6 months as prognostic risk factors for hepatic decompensation in pediatric onset AIH.^9^ The associations of baseline disease severity and early treatment response with long-term pediatric outcomes remain unclear, particularly in pediatric patient populations representative of the racial diversity in North America. In addition, pediatric AIH/ASC patients are particularly vulnerable to steroid-related complications, including obesity and short stature.^10^

The Autoimmune Liver Disease Network for Kids (A-LiNK) is a North American, multicenter consortium capturing data on pediatric patients with AIH/ASC^7^. The retrospective A-LiNK cohort has importantly analyzed key components at patient diagnosis that affect early disease course including biochemical remission, but predictors of long-term outcomes have not yet been elucidated. Here we investigate baseline and early treatment response predictors for liver clinical endpoints including hepatic decompensation, steroid-related complications, and treatment resistance. We also applied natural language processing to enable standardized extraction of baseline histologic data from diagnostic pathology reports across institutions.^11,12^

## Methods

### Study Participants (Figure 1)

A-LiNK (ClinicalTrials.gov: NCT05750498) is a multicenter learning health network established in 2021 to advance research and improve outcomes in pediatric autoimmune liver disease (AILD). We conducted a retrospective study of patients diagnosed with AIH or ASC between 2010 and 2020 across nine A-LiNK centers. Eligible participants included patients aged 2–21 years with AIH or ASC, a liver biopsy report available at diagnosis, and at least 12 months of follow-up after diagnosis. Patients were excluded if they lacked a diagnostic liver biopsy report, had less than 12 months of follow-up, or had primary sclerosing cholangitis without AIH overlap. All study protocols were reviewed by site-specific Institutional Review Boards (IRBs), with waiver of informed consent granted.

**Figure 1.**
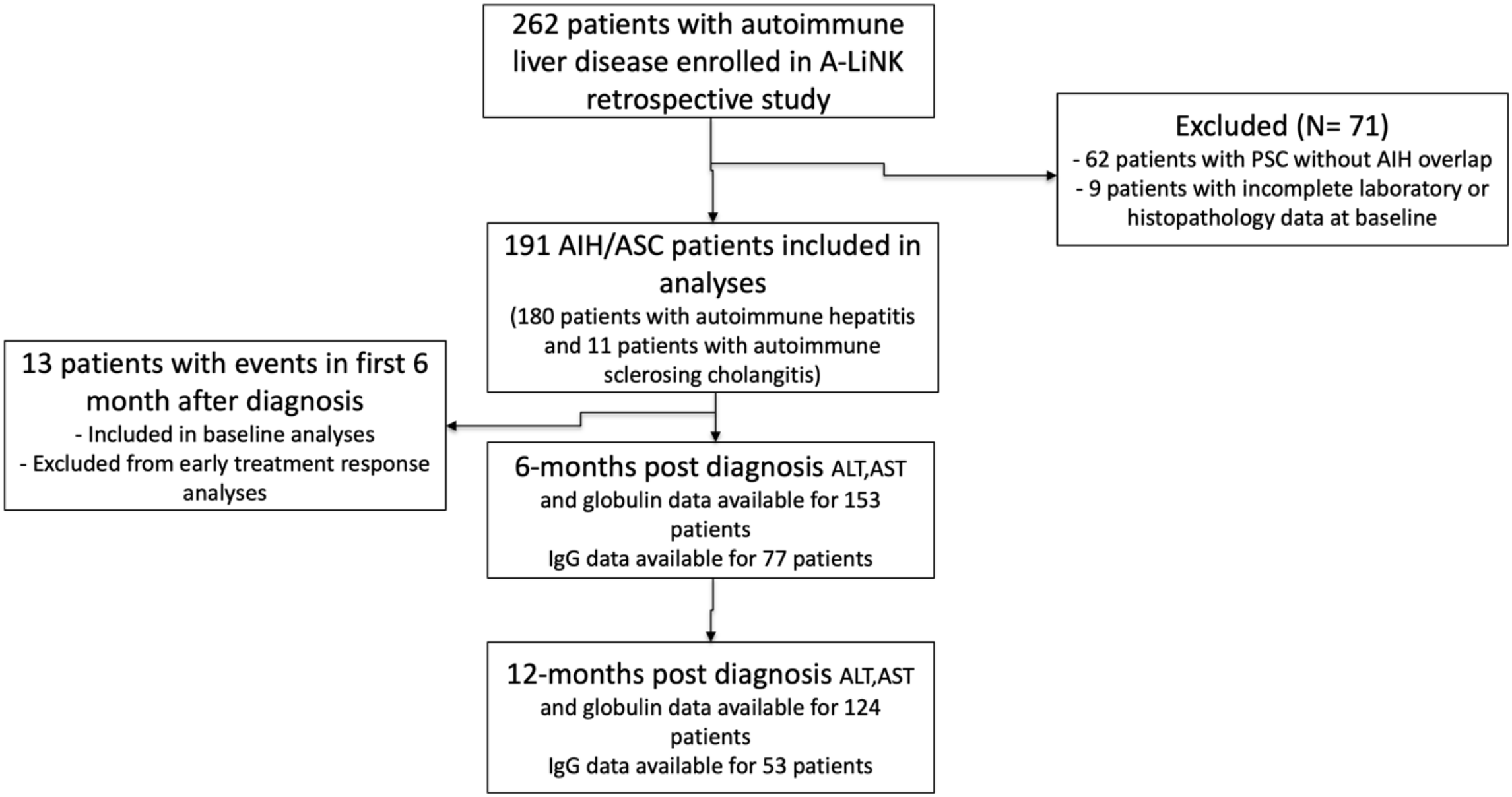
A study flow diagram depicting derivation of the analytic cohort from autoimmune liver disease patients enrolled in the multicenter A-LiNK retrospective study. Patients aged 2-21 years diagnosed between 2010 and 2020 were included.

### Baseline (at time of diagnosis) Characteristics

Data were collected using a Center for Clinical & Translational Science & Training (CCTST) Research Electronic Data Capture (REDCap) database, with quality assurance conducted in accordance with standard operating procedures.^13,14^ Demographic, clinical, laboratory, and histopathologic variables were recorded at the time of diagnosis (Supplemental Table 1).

### Baseline (at time of diagnosis) Histopathology Data Analysis

Deidentified histopathology reports obtained at diagnosis were independently reviewed by two investigators (SK and SC) to assess key histologic features of AIH/ASC^15,16^. Subsequently, the reports were analyzed using a large language model (LLM; openai-gpt-oss-120b) with reasoning capabilities^17^. Reports were standardized through scanning and base text conversion prior to analysis. The LLM extracted histologic features using structured prompts and a retrieval-augmented generation (RAG) framework^18-20^. Extracted variables included Ishak fibrosis stage (0–6), steatosis (present/absent), biliary changes (present/absent), centrilobular inflammation (present/absent), and necro-inflammatory activity (none, mild, or greater than mild). Advanced fibrosis was defined as Ishak stage 4–6. Multiple open-source LLMs and modalities were evaluated, including ChatGPT-4.0. Agreement between human reviewers and LLM outputs was assessed using F1 score and Cohen’s kappa statistic.

### Complete Biochemical Response

Complete biochemical response (CBR) was assessed at 6 and 12 months after diagnosis using alanine aminotransferase (ALT), aspartate aminotransferase (AST), immunoglobulin G (IgG), and globulin levels. Biochemical remission was assessed using two definitions of aminotransferase normalization: (a) a liberal definition, based on age- and sex-specific reference ranges for ALT and AST^21^, and (b) a stringent definition, based on thresholds of <26 U/L for boys and <22 U/L for girls).^22^ Six definitions of CBR were thus generated, combining the two aminotransferase definitions with three response markers (aminotransferases alone, plus normal IgG, or plus normal globulin), to determine which was most relevant to the outcomes of interest: CBR 1: liberal AST/ALT alone, CBR 2: strict AST/ALT alone, CBR 3: liberal AST/ALT + normal IgG, CBR 4: strict AST/ALT + normal IgG, CBR 5: liberal AST/ALT + normal globulin, CBR 6: strict AST/ALT + normal globulin, Normalization of IgG was defined according to laboratory reference ranges. Follow up IgG data was not available for the majority of the cohort, thus globulin was utilized as a surrogate for IgG following confirmation of a strong correlation between serum globulin and IgG level in our cohort at diagnosis, 6- and 12-months post diagnosis (Supplemental Table 2).^23^ Globulin was calculated as total protein minus albumin and its normalization was defined as below the age- and sex-specific upper limit of normal from the CALIPER database.^21^ For analyses of the association between complete biochemical response and outcomes, we excluded 13 patients who had a liver event within 6 months of diagnosis. In these patients, the event occurred before treatment response could be assessed.

### Outcomes

Three clinical outcomes were evaluated: (1) **Liver events:** Development of complications including variceal hemorrhage, ascites, hepatic encephalopathy, listing for or receipt of liver transplantation, biliary malignancy, or death; (2) **Corticosteroid-related complications:** New diagnoses occurring after treatment initiation, including obesity, stunting, cataracts, diabetes mellitus, hypertension, or low bone mineral density. Obesity was defined as a BMI z-score >1.64 (≥95th percentile) after diagnosis in patients with baseline BMI z-score <1.64 OR an increase of BMI z score by 1 during follow-up, compared to baseline. Stunting was defined as a decrease in height-for-age z-score ≥1 after diagnosis^10^; and (3) **Treatment resistance:** Persistent corticosteroid (predniso(lo)ne or budesonide) use or occurrence of on-treatment disease flares ≥18 months after diagnosis.

### Statistical Analysis

Baseline characteristics of the A-LiNK cohort are summarized as medians (range) for continuous variables and as counts (percentages) for categorical variables (Supplemental Table 1). Continuous variables were compared between outcome subgroups using the Wilcoxon rank-sum test, and categorical variables using Fisher’s exact test. To account for multiple comparisons, p values were adjusted using the false discovery rate (FDR) method, with FDR ≤0.05 considered statistically significant.

To build multivariable predictive models for each outcome, all baseline clinical and demographic variables were entered into a bootstrap-enhanced least absolute shrinkage and selection operator (boLASSO) approach. Missing values were imputed with median values to preserve the full sample size. LASSO variable selection was performed across 1,000 bootstrapped samples, and variables selected in more than 75% of samples were retained for the final models. Logistic regression models were then constructed using the retained variables and evaluated by leave-one-out cross-validation. Model performance was assessed using the area under the receiver operating characteristic curve (AUC) and the Brier score, with a predefined Brier score threshold of ≤0.10 so that only highly predictive models were considered significant. For analyses of early treatment response variables as predictors of the three outcomes, only variables with both AUC >0.70 and p <0.05 were considered significant. All analyses were performed using SAS version 9.4 (SAS Institute, Cary, NC).

## Results

A total of 191 pediatric patients with AIH/ASC (11 ASC) were included, with a median follow-up duration of 1,166 days. Of these participants, 62.1 % were female, 68.1% were White,19.4% were Black, 75% had type 1 AIH, 8.3% had type 2 AIH and 16.7% had seronegative AIH. In this cohort, 28 (14.7%) experienced liver events, 62 (32.4%) developed steroid-related side effects and 108 (56.5%) met our definition of treatment resistance. The overlap among liver events, steroid complications, and treatment resistance is shown in Supplemental Figure 1. This shows that the majority of children with liver events (64.3%) and steroid complications (77.4%) had treatment resistance. Of the liver events, 13 (46.4%) occurred in the first 6 months, while 15 (53.6%) occurred after 6 months of diagnosis. Liver decompensating events included ascites (N=7), hepatic encephalopathy (N=1), and liver transplant listing (N=22); some patients had more than one event. No deaths were reported in our cohort during the study duration. Steroid related complications included 26 patients with new obesity (13.6%), 40 patients with stunting (20.9%), 2 patients with hypertension, and 1 patient with diabetes mellitus. Among patients with treatment resistance, 68 (62.9%) met the definition based on persistent corticosteroid use ≥ 18 months after diagnosis, while 40 (37.0%) met the definition due to an on-treatment flare. Of the 68 patients with persistent corticosteroid, 34 (50.0%) were on prednisone doses >5 mg/day.

The distribution of baseline (at time of diagnosis) demographic, clinical, laboratory, and treatment variables stratified by outcomes is presented in Supplemental Table 1. Patients who developed liver events had significantly higher bilirubin (p=0.039), INR (p< 0.001), protein (p=0.045), FIB-4 scores (p=0.038) and lower albumin (p <0.001) and platelet counts (p=0.045) at diagnosis. None of the baseline characteristics were different between patients who developed treatment resistance and those who did not. AIH/ASC patients who went on to develop steroid complications were younger (p=0.014) and had lower serum creatinine (p=0.035) at diagnosis. LLM-driven interpretation of histopathology reports showed that 20.9% had advanced fibrosis, 10% had steatosis, 24% had centrilobular changes, 50.8% had biliary changes, and 40.2% had more than mild inflammation at diagnosis (Table 2). Agreement between human assessment and LLM-driven interpretation of histopathology reports, measured using Cohen’s kappa, was as follows: fibrosis (κ = 0.81), steatosis (κ = 0.79), centrilobular changes (κ = 0.77), necroinflammation (κ = 0.57), and biliary changes (κ = 0.77). Pediatric AIH/ASC patients who went on to develop liver events (37.0% vs. 19.0%, p=0.45) or treatment resistance (25.0% vs. 16.7%, p=0.24) had a higher incidence of advanced fibrosis on diagnostic liver biopsy; although this did not reach statistical significance (Table 2).

Results of the bootstrapped LASSO evaluating baseline predictors of outcomes are presented in Table 1. Low albumin, elevated INR, Black race, and interaction between race and sodium levels at diagnosis were associated with an increased risk of liver-related events (AUC 0.88; Brier score 0.10). Black patients with higher sodium levels were more likely to experience an adverse liver event than Black subjects with lower sodium levels (p=0.02) (Supplemental Figure 2A). Using a per-subject probability cutoff of 0.13 (selected using Youden’s index), sensitivity and specificity were optimized at 0.79 and 0.82, respectively (Figure 2A). Subjects were classified as model-predicted high-risk based on a liver-event probability cut-off of >0.13, which approximated the incidence of liver-events in our cohort. Kaplan–Meier analysis demonstrated significantly worse liver event–free survival among subjects classified as high risk compared with those classified as low risk (p<0.001; Figure 2B). Patients identified as high risk by the model also exhibited higher ALT and AST levels during the first year following diagnosis. Notably, differences in liver enzyme levels between the high- and low-risk groups became more pronounced during months 6–12 after diagnosis (Figure 2C–D).

**Figure 2.**
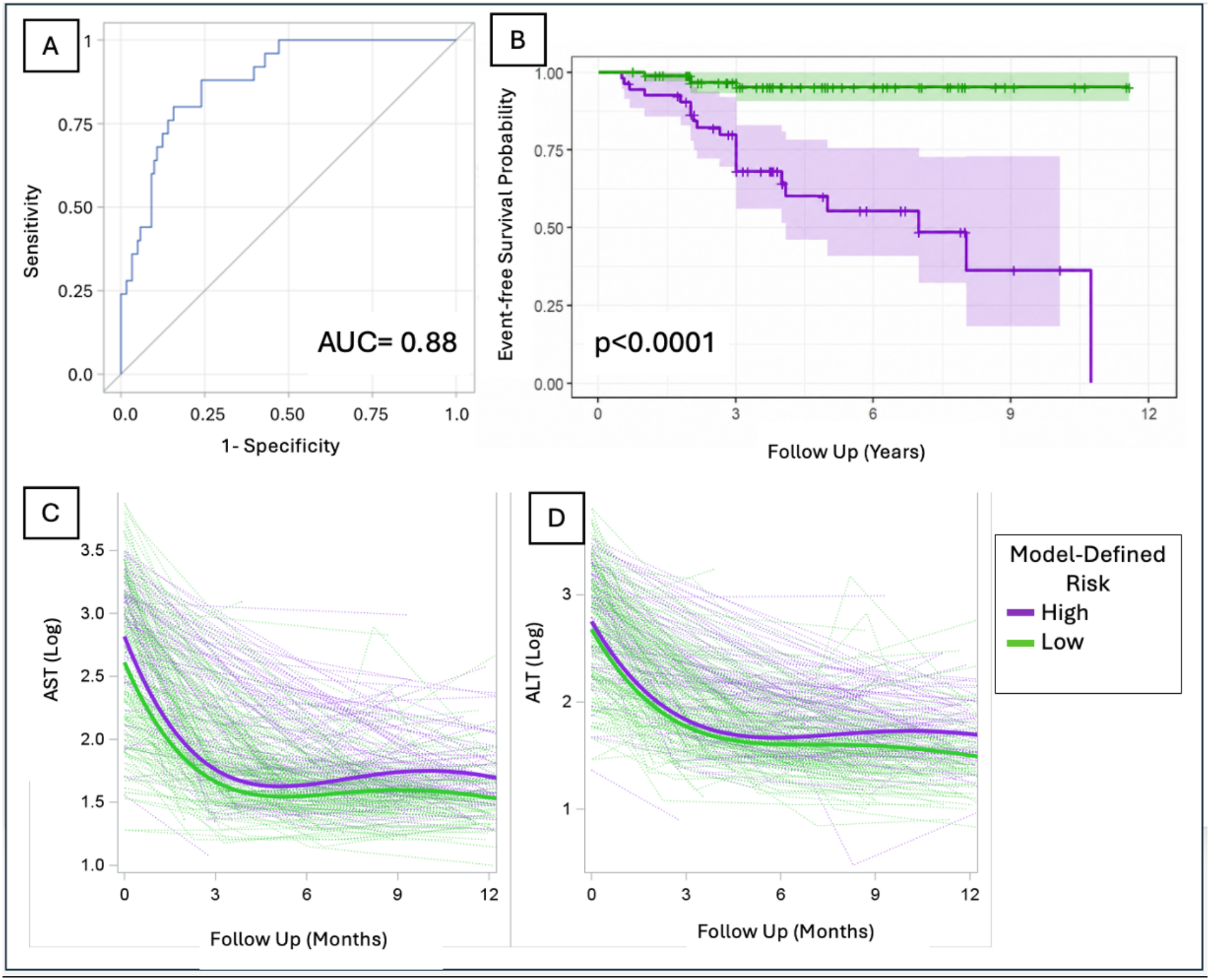
Results of the bootstrapped LASSO model for predicting liver events. (A) ROC curve showing model performance for liver event prediction. (B) Kaplan–Meier analysis of liver event–free survival stratified by model-predicted risk group. (C–D) Longitudinal trajectories of AST (C) and ALT (D) levels during the first year after diagnosis in model-predicted high-risk and low-risk subjects.

**Table 1:** Results of Bootstrap LASSO regression analyses used to elucidate baseline variables that predict adverse outcomes in AIH/ASC patients. Abbreviations: AUC, area under the receiver operating characteristic curve; INR, international normalized ratio; LASSO, least absolute shrinkage and selection operator; SE, standard error.

| **Outcome and baseline variable** | **β** | **SE** | **p** | **AUC** | **Brier score** |
|---|---|---|---|---|---|
| **Liver event** |  |  |  | **0.88** | **0.10** |
| Intercept | −51.75 | 17.07 | 0.002 |  |  |
| Albumin | −1.16 | 0.45 | 0.010 |  |  |
| INR | 1.72 | 0.60 | 0.004 |  |  |
| Black race | 36.50 | 16.89 | 0.031 |  |  |
| Sodium × Black race | −0.27 | 0.12 | 0.029 |  |  |
| **Treatment resistance** |  |  |  | **0.67** | **0.22** |
| Intercept | −1.52 | 0.64 | 0.017 |  |  |
| INR | 1.19 | 0.48 | 0.015 |  |  |
| Ishak fibrosis stage | 0.18 | 0.09 | 0.053 |  |  |
| Steatosis | −1.05 | 0.54 | 0.051 |  |  |
| **Steroid complications** |  |  |  | **0.74** | **0.20** |
| Intercept | 0.06 | 1.90 | 0.974 |  |  |
| Age at diagnosis, years | −0.14 | 0.04 | <0.001 |  |  |
| Non-Hispanic ethnicity | 1.88 | 0.81 | 0.021 |  |  |
| Albumin | −0.61 | 0.28 | 0.030 |  |  |
| Necroinflammation | −0.46 | 0.25 | 0.061 |  |  |
| Centrilobular changes | −0.08 | 0.52 | 0.875 |  |  |
| Black race | 0.02 | 0.23 | 0.935 |  |  |
| Centrilobular changes × Black race | −1.02 | 0.52 | 0.050 |  |  |

**Table 2:** Distribution of baseline histopathologic variables analyzed by LLM in AIH/ASC patients with outcomes of interest as compared to the entire cohort of patients. Values are n (%) of patients with an evaluable biopsy for each feature; percentages are column percentages. *p values are FDR-adjusted (Fisher’s exact test). Advanced fibrosis was defined as Ishak stage ≥4 Abbreviations: AIH, autoimmune hepatitis; ASC, autoimmune sclerosing cholangitis; FDR, false discovery rate.

| **Variable** | **Full cohort** | **Liver event** |  | **Steroid complications** |  | **Treatment resistance** |  |
|  | **N = 191** | **n = 28** |  | **n = 62** |  | **n = 108** |  |
|  | n (%) | n (%) | FDR p* | n (%) | FDR p* | n (%) | FDR p* |
|---|---|---|---|---|---|---|---|
| Ishak fibrosis stage |  |  | 0.450 |  | 0.590 |  | 0.455 |
| 0 | 37 (20.0) | 7 (25.9) |  | 12 (19.4) |  | 18 (16.8) |  |
| 1 | 50 (27.0) | 5 (18.5) |  | 12 (19.4) |  | 27 (25.2) |  |
| 2 | 20 (10.8) | 2 (7.4) |  | 7 (11.3) |  | 11 (10.3) |  |
| 3 | 38 (20.5) | 3 (11.1) |  | 18 (29.0) |  | 24 (22.4) |  |
| 4 | 18 (9.7) | 3 (11.1) |  | 8 (12.9) |  | 10 (9.3) |  |
| 5 | 14 (7.6) | 4 (14.8) |  | 4 (6.5) |  | 12 (11.2) |  |
| 6 | 8 (4.3) | 3 (11.1) |  | 1 (1.6) |  | 5 (4.7) |  |
| Advanced fibrosis | 40 (20.9) | 10 (37.0) | 0.450 | 13 (20.9) | 1.000 | 27 (25.0) | 0.240 |
| Steatosis | 19 (10.1) | 3 (11.1) | 1.000 | 6 (9.7) | 0.590 | 7 (6.5) | 0.455 |
| Centrilobular changes | 46 (24.3) | 7 (25.9) | 0.972 | 11 (17.7) | 1.000 | 22 (20.6) | 0.240 |
| Biliary changes | 96 (50.8) | 14 (51.9) | 0.972 | 35 (56.5) | 0.590 | 51 (47.7) | 0.352 |
| Necroinflammatory activity |  |  | 0.972 |  | 0.659 |  | 0.887 |
| None | 31 (16.4) | 3 (11.1) |  | 12 (19.4) |  | 19 (17.8) |  |
| Mild | 82 (43.4) | 12 (44.4) |  | 29 (46.8) |  | 46 (43.0) |  |
| More than mild | 76 (40.2) | 12 (44.4) |  | 21 (33.9) |  | 42 (39.3) |  |

Bootstrapped LASSO derived models evaluating baseline predictors of treatment resistance (AUC 0.67; Brier score 0.22) and steroid-related complications (AUC 0.74; Brier score 0.20) failed to meet the predefined performance criteria of Brier score ≤ 0.10 (Table 1). Higher INR at diagnosis, higher Ishak fibrosis score, and absence of steatosis on diagnostic liver biopsy were associated with treatment resistance. Younger age, lower albumin at diagnosis, non-Hispanic ethnicity, greater necro-inflammatory activity on diagnostic liver biopsy, and an interaction between race and centrilobular changes on diagnostic liver biopsy were associated with steroid-related complications (Table 1). Black patients with centrilobular changes on diagnostic liver biopsy experienced higher rates of steroid-related complications than non-Black patients and Black patients without centrilobular changes (Supplemental Figure 2B; *p* = 0.05). Sensitivity and specificity were not computed for models failing the Brier score cutoff.

Data used to define biochemical response using ALT/AST and/or serum globulin levels were available for 87% of patients at 6 months and 69% at 12 months post-diagnosis. In contrast, data used to define biochemical response using ALT/AST and IgG levels were available for 43 % and 30% of patients at 6 and 12 months, respectively. IgG and globulin levels showed strong correlation at diagnosis, 6 months- and 12 months after diagnosis (Supplemental Table 2). Multiple biochemical response definitions were evaluated using laboratory-defined upper limits of normal (ULN) between 40-45 IU/L, and strict ULN thresholds for ALT between 22 and 26 IU/L, serum globulin, and IgG levels at both time points (Table 3). Among these, lack of biochemical response, defined as failure to normalize ALT and AST using age and sex specific thresholds at 12 months, was the strongest predictor of developing liver events (AUC 0.74, p=0.008), followed by lack of normalization of ALT and AST using age and sex specific thresholds, at 6 months post diagnosis (AUC 0.68, p =0.012). Incorporating normalization of globulin into this definition did not improve its discriminative ability for predicting liver events (Table 3). Among patients classified as high risk by bootstrapped LASSO model at baseline and who did not achieve complete biochemical response (CBR) at 12 months, 57.1% experienced a liver event. In contrast, only 1.8% of patients classified as low risk by bootstrapped LASSO derived model at baseline who achieved CBR at 12 months experienced a liver event.

**Table 3:**
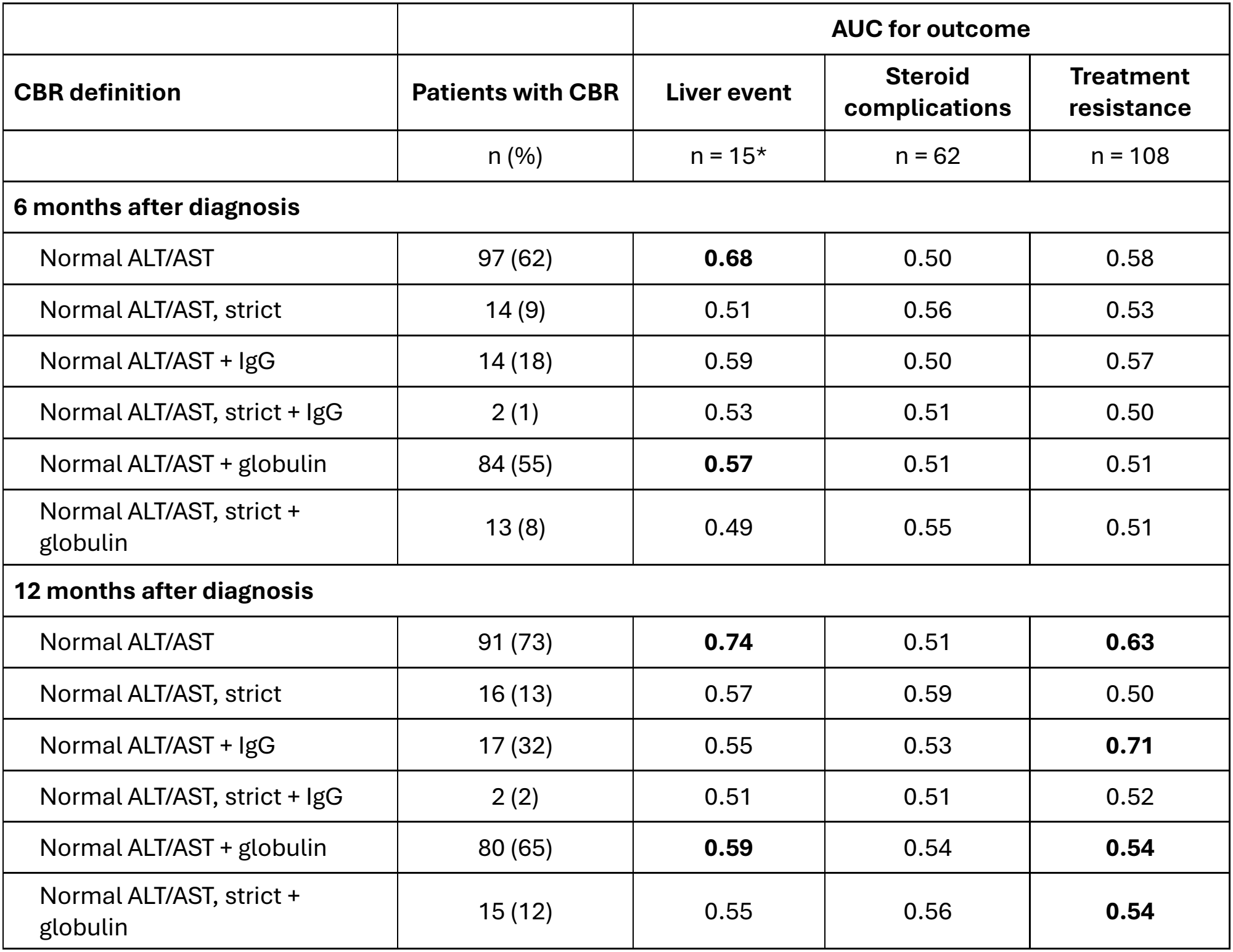
Univariate analyses showing the predictive capability of various definitions of early biochemical response for the three outcomes of interest. Numbers in bold are significant predictors of outcome at p<0.05. (AST = Aspartate aminotransferase, ALT = Alanine aminotransferase, IgG = immunoglobulin G, Strict definition of normal AST and ALT was ≤26 for boys and ≤ 22 for girls). *Excludes 13 patients who had a liver event within 6 months of diagnosis, before treatment response could be assessed. Percentages are calculated among patients with the required laboratory values available at each time point. CBR definitions: normal ALT/AST, both within age- and sex-specific reference ranges; normal ALT/AST, strict, both <26 U/L in boys and <22 U/L in girls; + IgG or + globulin, with IgG or globulin also within the normal range. Abbreviations: ALT, alanine aminotransferase; AST, aspartate aminotransferase; AUC, area under the receiver operating characteristic curve; CBR, complete biochemical response; IgG, immunoglobulin G.

|  |  | **AUC for outcome** |  |  |
| **CBR definition** | **Patients with CBR** | **Liver event** | **Steroid complications** | **Treatment resistance** |
|  | n (%) | n = 15* | n = 62 | n = 108 |
|---|---|---|---|---|
| **6 months after diagnosis** |  |  |  |  |
| Normal ALT/AST | 97 (62) | **0.68** | 0.50 | 0.58 |
| Normal ALT/AST, strict | 14 (9) | 0.51 | 0.56 | 0.53 |
| Normal ALT/AST + IgG | 14 (18) | 0.59 | 0.50 | 0.57 |
| Normal ALT/AST, strict + IgG | 2 (1) | 0.53 | 0.51 | 0.50 |
| Normal ALT/AST + globulin | 84 (55) | **0.57** | 0.51 | 0.51 |
| Normal ALT/AST, strict + globulin | 13 (8) | 0.49 | 0.55 | 0.51 |
| **12 months after diagnosis** |  |  |  |  |
| Normal ALT/AST | 91 (73) | **0.74** | 0.51 | **0.63** |
| Normal ALT/AST, strict | 16 (13) | 0.57 | 0.59 | 0.50 |
| Normal ALT/AST + IgG | 17 (32) | 0.55 | 0.53 | **0.71** |
| Normal ALT/AST, strict + IgG | 2 (2) | 0.51 | 0.51 | 0.52 |
| Normal ALT/AST + globulin | 80 (65) | **0.59** | 0.54 | **0.54** |
| Normal ALT/AST, strict + globulin | 15 (12) | 0.55 | 0.56 | **0.54** |

Lack of normalization of ALT/AST (using age and sex specific threshold) and serum IgG at 12 months was the strongest predictor of treatment resistance (AUC 0.71, p=0.003). Incorporating normalization of globulin into this definition did not improve its discriminative ability for predicting treatment resistance at 6-month (AUC 0.51, p =0.01) and 12-month (AUC 0.54, p =0.04) after diagnosis. At 18 months post-diagnosis, mean AST (35 U/L vs. 25 U/L, p=0.002) and ALT (34 U/L vs. 27 U/L, p=0.005) were higher for patients who developed treatment resistance, compared to those who did not. None of the definitions of biochemical response at 6 or 12 months after diagnosis predicted steroid-related complications

## Discussion

In this multicenter North American cohort of children with AIH/ASC, 15% developed liver decompensating events. Black race and markers of impaired hepatic synthetic function at diagnosis, particularly lower albumin and higher INR, are independently associated with an increased risk of liver events, whereas histopathological stage of fibrosis on diagnostic liver biopsy are not. Baseline LASSO regression model-defined high-risk patients also demonstrate elevated aminotransferase levels during the first year after diagnosis. Failure to achieve aminotransferase normalization at 6 and 12 months, especially at 12 months, is associated with a greater risk of subsequent liver events. Moreover, failure to normalize both aminotransferases and serum IgG by 12 months is the strongest predictor of treatment resistance. In contrast, apart from younger age at diagnosis, neither baseline characteristics nor early treatment response measures predict corticosteroid-related complications. Collectively, these findings support a risk-stratified approach to management and suggest that repeat liver biopsy and earlier escalation to second-line therapy should be considered in patients who fail to achieve complete biochemical response by 12 months after diagnosis. Furthermore, normalization of aminotransferases with concurrent normalization of serum IgGby 12 months post-diagnosis may represent a clinically meaningful surrogate endpoint for future pediatric AIH/ASC therapeutic trials as it confers the lowest risk for future clinical liver endpoints or treatment refractory disease.

Our findings are consistent with previous pediatric AIH studies that reported high overall native liver survival.^24,25^ In contrast, a single-center study of 117 children with type 1 or type 2 AIH diagnosed between 1973 and 2002 reported a 30-year native liver survival of only 61%, after a median follow-up of 20 years in survivors.^9^ This suggests that liver events accumulate with longer follow-up, which is particularly relevant for children diagnosed with AIH or ASC early in life, who face decades of disease. The incidence of corticosteroid-related complications in our study is similar to previously reported rates in pediatric AIH.^10,26^ More than half the patients in our study display long-term treatment resistance, either due to persistent corticosteroid use or due to on-treatment flare.

In our cohort, patients who subsequently developed liver-related events exhibit laboratory markers of liver fibrosis, including higher FIB-4 scores, lower platelet counts, and diminished hepatic function such as elevated INR and bilirubin levels, and lower serum albumin concentrations at diagnosis. Among these variables, multivariable analyses identify higher INR and lower albumin as the strongest independent predictors of subsequent liver events. Our findings are in agreement with a previously published adult meta-analysis and a multicenter pediatric study, which also showed that baseline laboratory characteristics at diagnosis predicted long-term native liver survival.^25,27^ Consistent with prior studies in North America, we also observe an association between Black race and poorer AIH-related outcomes.^28-31^ The interaction between race and serum sodium should be interpreted cautiously as the number of Black children who developed liver events (N=10) and those without events (N=27) is small. The reason for marginally, and maybe clinically not significant increased serum sodium concentrations of 140 mEq/L in Black children with liver events compared with 137 mEq/L in Black children without liver events is unknown. Hyponatremia is more common in cirrhosis and liver failure, as captured in the MELD-Na score of liver associated mortality, but occasionally severe liver dysfunction is accompanied by increased serum sodium concentrations conferring worse prognosis of liver disease.^32^

In our cohort, AIH patients with these adverse baseline characteristics have persistently higher aminotransferase levels during the first year after diagnosis. Furthermore, Kaplan-Meier analyses demonstrate that patients with these adverse baseline characteristics continue to accrue liver events throughout follow-up and not just in the immediate post-diagnosis period. Younger age at diagnosis is also associated with corticosteroid toxicity, potentially reflecting the greater impact of corticosteroid exposure on growth and obesity risk in prepubertal children.^33,34^ In our study, baseline clinical and laboratory characteristics, as well as predictive models derived from these variables, demonstrate limited ability to predict which patients would develop treatment resistance, indicating that current treatment protocols are insufficient to induce durable, steroid-free remission in most patients, rather than lacking efficacy only in those with advanced disease at diagnosis.

In our cohort, failure to achieve biochemical remission (normalization of aminotransferases using age and sex specific thresholds) at 6 and 12 months following diagnosis is a strong predictor of future liver decompensation. Of the two assessment points, biochemical remission at 12 months demonstrates the highest discriminative ability for subsequent outcomes. Use of stricter aminotransferase thresholds to define biochemical remission and incorporation of serum IgG do not improve predictive ability for liver events, likely because only a small number of patients achieved these more stringent biochemical targets. Achieving complete biochemical response at 12 months is associated with a marked reduction in liver events among children at low baseline risk (1.8% vs. 20%) but offers limited protection among those at high baseline risk (48% vs. 57%). This suggests that biochemical response and baseline risk provide complementary prognostic information. Adult studies have reported that failure to achieve biochemical remission by 6 months, rather than 12 months, is associated with adverse long-term outcomes in AIH.^4,8^ More broadly, treatment nonresponse has consistently been linked to worse clinical outcomes across multiple AIH cohorts.^4,8,27^ We further examined predictors of treatment resistance developing later in the disease course (>18 months after diagnosis). In our study, failure to normalize both serum aminotransferases and IgG by 1 year emerges as the strongest predictor of long-term treatment resistance. A recently published study found that serum IgG levels correlated with histologic disease activity at both diagnosis and follow-up in pediatric AIH patients.^35^ Whether IgG normalization should be part of the response definition used to predict transplantation and death remains debated in adult AIH. In a recent multicenter study from Canada, sustained elevation of serum aminotransferases, but not of IgG, was associated with poorer long-term outcomes.^8^ Importantly, persistent IgG elevation fails to improve prediction of future liver endpoints in our study of pediatric onset AIH, but it may be critical in assessment of efficacy of maintenance immunosuppression by drug type and dose in preventing future AIH flares and successful withdrawal of corticosteroids. Notably, early treatment responses at 6 and 12 months post-diagnosis do not predict the development of corticosteroid-related complications, indicating that factors driving treatment resistance and steroid toxicity may differ.

Recent studies have successfully applied natural language processing (NLP) approaches to extract clinically relevant histopathologic information from pathology reports in patients with MASLD.^11,12^ Using a similar approach, we leveraged large language model (LLM)-assisted extraction of data from liver biopsy reports in children with AIH/ASC. The prevalence of cirrhosis (11.5%) and advanced fibrosis (20.9%) at diagnosis in our cohort is substantially lower than the prevalence of cirrhosis reported in adult AIH cohorts (28–33%) and lower than a previously published pediatric AIH/ASC cohort from a single tertiary referral center in the United Kingdom (29%).^1,36,37^ Beyond fibrosis, we evaluated additional histopathologic features relevant to autoimmune hepatitis. Notably, we identify a possible interaction between Black race and centrilobular changes on diagnostic liver biopsy in predicting steroid-related complications. Centrilobular changes may reflect a more acute and severe presentation of AIH and, in the absence of classic portal-based histologic features, may contribute to diagnostic delay.^38,39^ In our study, LLM-extracted histopathologic features, including fibrosis stage, are not associated with liver events, in contrast to a recently published meta-analysis of adult AIH studies.^27^ Our findings suggest that advanced fibrosis at diagnosis may be less common and less prognostically impactful in pediatric AIH than in adult populations.

Several limitations of our histopathologic analyses should be considered. Histopathologic data were extracted from pathology reports generated by multiple pathologists across different centers over a 10-year period. While there is strong agreement between LLM- and human-based analyses of these reports, this approach is inherently less robust than a centralized prospective or retrospective review of histopathology slides by expert pathologists. Histologic staging of fibrosis at AIH diagnosis is challenging in the presence of significant necro-inflammatory activity, which was observed in 40% of our cohort.^40^ A recent study addressed this limitation using second harmonic generation (SHG) microscopy combined with artificial intelligence-based analysis of unstained liver biopsy specimens, enabling objective quantification of fibrosis at diagnosis in patients with autoimmune liver disease.^41^ The study demonstrated that SHG-based quantification of fibrosis patterns was predictive of adverse liver outcomes.

Although our study included a large, racially and geographically diverse multicenter cohort, its retrospective design remains an important limitation. The relatively short median follow-up of 3.2 years reduces the ability to assess baseline and response predictors for event free survival 10-20 years after diagnosis. Serum IgG measurements at 6 and 12 months after diagnosis were available for only a subset of patients, potentially limiting the assessment of early treatment response. Additional limitations related to the histopathologic analyses are discussed above. While baseline clinical and laboratory variables are more strongly associated with liver-related outcomes, they demonstrate limited predictive value for corticosteroid-related complications and treatment resistance. Furthermore, the relatively small number of adverse events occurring in the midterm follow-up of AIH after diagnosis resulted in limited subgroup sizes for some analyses. Under these conditions, interaction terms selected by LASSO regression may be unstable. Accordingly, the observed interactions between race and serum sodium, as well as race and histopathologic features, should be interpreted cautiously and considered hypothesis-generating until validated in independent cohorts before biological inferences are drawn. Prospective validation of response criteria identified in this retrospective cohort study is needed to determine surrogate endpoints for urgently needed clinical trials of novel therapies to improve the outcome of maintenance therapy for pediatric AIH which fails to achieve corticosteroid-free biochemical remission in more than 50% of affected children and young adults.

## Ethics Statement

This retrospective multicenter study was approved by the Institutional Review Board (IRB) at each participating institution. The study was conducted in accordance with the ethical principles of the Declaration of Helsinki and applicable institutional guidelines. Given the retrospective nature of the study and the use of existing clinical data, informed consent was waived by the respective IRBs

## Data Availability Statement

The data underlying this study are not publicly available because they contain protected health information and are subject to institutional and ethical restrictions. De-identified data may be made available from the corresponding author upon reasonable request and with appropriate institutional approvals.

## Funding Source

Research reported in this publication was supported by the Washington University Institute of Clinical and Translational Sciences grant from the National Center for Advancing Translational Sciences (NCATS) of the National Institutes of Health (NIH). The content is solely the responsibility of the authors and does not necessarily represent the official view of the NIH

## Abbreviations

AIH: Autoimmune Hepatitis
ASC: Autoimmune Sclerosing Cholangitis
ALT: Serum Alanine Aminotransferase
AST: Serum Aspartate Aminotransferase
IgG: Serum Immunoglobulin G level
LLM: Large Language Model
boLASSO: Bootstrap-enhanced least absolute shrinkage and selection operator
IǪR: Interquartile range
IRB: Institutional review board
AUC: Area Under Curve
LT: Liver transplantation
MELD: Model for end-stage liver disease score
PELD: Pediatric model for end-stage liver disease

## Notes

### Competing Interest Statement

The authors have declared no competing interest.

### Clinical Protocols

https://www.clinicaltrials.gov/study/NCT05750498

### Author Declarations

This retrospective, multi-center study was reviewed and approved, determined exempt, or granted a waiver by the relevant ethics committees at each participating institution. The Cincinnati Children's Hospital Institutional Review Board at Cincinnati Children's Hospital Medical Center (IRB #2021-0390) approved a waiver of authorization for the use and disclosure of protected health information for research. The Nationwide Children's Hospital Institutional Review Board at Nationwide Children's Hospital (STUDY00002201) determined that the study met criteria for waiver of HIPAA authorization and waiver/alteration of informed consent. The University of Pittsburgh Institutional Review Board at University of Pittsburgh (STUDY21100098) granted a waiver of HIPAA authorization. The Seattle Children's Institutional Review Board at Seattle Children's Hospital (STUDY00003732) determined that the research involved no greater than minimal risk. The Children's Healthcare of Atlanta Institutional Review Board at Children's Healthcare of Atlanta (STUDY00001234) waived requirements for written informed consent, parental permission, and assent. The University of California San Francisco Institutional Review Board at University of California, San Francisco (IRB #21-35484) waived the requirement for individual HIPAA authorizations. The Washington University in St. Louis Institutional Review Board at Washington University in St. Louis (IRB #22111134) issued an exempt determination. The University of Minnesota Institutional Review Board at University of Minnesota (STUDY00014650) determined that the study involved no greater than minimal risk and granted a waiver of informed consent. The Stanford University Human Research Protection Program at Stanford University (eProtocol #63350) determined that the research met criteria for minimal-risk review. All approvals, exemptions, and waivers were obtained in accordance with applicable institutional policies and federal regulations prior to data collection and analysis.

