## Supplemental Material for "Baseline Liver Dysfunction and Early Biochemical Response Predict Outcomes in Pediatric Autoimmune Hepatitis and Autoimmune Sclerosing Cholangitis: A U.S. Multicenter Study"

**Supplemental Materials**

| **Variable** | **Full cohort** | **Liver event** | | **Steroid complications** | | **Treatment resistance** | |
| --- | --- | --- | --- | --- | --- | --- | --- |
|  | **N = 191** | **n = 28** | | **n = 62** | | **n = 108** | |
|  | Median (range) or n (%) | Median (range) or n (%) | FDR p* | Median (range) or n (%) | FDR p* | Median (range) or n (%) | FDR p* |
| **Demographics** | | | | | | | |
| Age at diagnosis, years | 12.8 (0.8, 20.7) | 13.6 (1.3, 20.7) | 0.956 | 11.0 (5.0, 13.6) | 0.014 | 12.9 (8.9, 15.3) | 0.965 |
| Female sex | 118 (62.1) | 17 (60.7) | 1.000 | 37 (59.7) | 0.750 | 70 (65.4) | 0.863 |
| Hispanic ethnicity | 19 (10.6) | 2 (7.1) | 0.957 | 2 (3.6) | 0.420 | 10 (10.1) | 1.000 |
| Race |  |  | 0.293 |  | 0.589 |  | 0.975 |
| Asian | 4 (2.1) | 0 (0) |  | 2 (3.2) |  | 3 (2.8) |  |
| Black | 37 (19.4) | 10 (35.7) |  | 15 (24.2) |  | 21 (19.4) |  |
| White | 130 (68.1) | 17 (60.7) |  | 42 (67.8) |  | 74 (68.5) |  |
| Other | 20 (10.5) | 1 (3.6) |  | 3 (4.8) |  | 10 (9.3) |  |
| **Clinical** | | | | | | | |
| Diagnosis |  |  | 0.650 |  | 0.589 |  | 0.965 |
| AIH | 180 (94.0) | 28 (100) |  | 56 (90.3) |  | 101 (93.5) |  |
| ASC | 11 (6.0) | 0 (0) |  | 6 (9.7) |  | 7 (6.5) |  |
| Inflammatory bowel disease | 23 (12.0) | 1 (3.6) | 0.398 | 7 (11.3) | 1.000 | 12 (11.1) | 0.965 |
| Autoantibody profile |  |  | 0.154 |  | 1.000 |  | 0.368 |
| Type 1 AIH | 117 (75.0) | 15 (57.7) |  | 38 (74.5) |  | 70 (76.9) |  |
| Type 2 AIH | 13 (8.3) | 2 (7.7) |  | 4 (7.8) |  | 10 (10.9) |  |
| Seronegative | 26 (16.7) | 9 (34.6) |  | 9 (17.7) |  | 11 (12.1) |  |
| Systolic BP, mm Hg | 111.5 (80, 146) | 114.5 (89, 143) | 0.390 | 113 (80, 140) | 0.750 | 112 (80, 146) | 0.965 |
| Diastolic BP, mm Hg | 65.5 (40, 88) | 66 (52, 80) | 0.977 | 66 (59.5, 72.5) | 0.722 | 65.5 (40, 88) | 0.966 |
| BMI, kg/m² | 19.1 (12.6, 43.7) | 20.0 (13.6, 43.7) | 0.957 | 17.9 (12.6, 35.4) | 0.589 | 19.2 (12.6, 43.7) | 0.965 |
| BMI z-score | 0.5 (−3.3, 5.9) | 0.4 (−1.7, 2.2) | 1.000 | 0.7 (−3.3, 2.6) | 0.668 | 0.4 (−3.3, 3.2) | 1.000 |
| Weight-for-age z-score | 0.6 (−3.2, 3.4) | 0.6 (−2.0, 2.5) | 1.000 | 0.8 (−2.4, 2.8) | 0.589 | 0.6 (−3.2, 3.0) | 0.975 |
| Height-for-age z-score | 0.3 (−3.4, 3.2) | 0.3 (−1.9, 3.1) | 1.000 | 0.4 (−3.4, 3.2) | 0.650 | 0.3 (−3.4, 3.2) | 0.975 |
| **Laboratory** | | | | | | | |
| Sodium, mEq/L | 139 (125, 144) | 139 (133, 144) | 0.410 | 139 (125, 144) | 0.750 | 139 (125, 144) | 1.000 |
| Creatinine, mg/dL | 0.5 (0.1, 10.2) | 0.5 (0.2, 1.2) | 1.000 | 0.4 (0.1, 10.2) | 0.035 | 0.5 (0.1, 10.2) | 0.965 |
| Total protein, g/dL | 7.1 (1.0, 10.6) | 7.2 (1.0, 10.6) | 0.045 | 7.7 (4.7, 10.4) | 0.722 | 7.6 (1.0, 10.6) | 0.975 |
| Albumin, g/dL | 3.7 (2.0, 4.9) | 3.1 (2.2, 4.7) | <0.001 | 3.6 (2.2, 4.9) | 0.280 | 3.7 (2.0, 4.8) | 0.965 |
| ALT, IU/L | 491 (12, 6450) | 563 (47, 2851) | 1.000 | 426 (23, 3344) | 0.650 | 530 (12, 5102) | 0.965 |
| AST, IU/L | 450 (19, 7561) | 822 (50, 3132) | 0.507 | 535.5 (27, 4547) | 0.782 | 546 (27, 5373) | 0.955 |
| Total bilirubin, mg/dL | 1.8 (0.1, 30.7) | 5.3 (0.1, 22.1) | 0.039 | 2.0 (0.1, 26.8) | 0.995 | 2.4 (0.1, 30.7) | 0.534 |
| Direct bilirubin, mg/dL | 1.4 (0, 26.3) | 5.5 (0.1, 16.6) | 0.039 | 1.8 (0, 17.2) | 0.868 | 1.7 (0, 26.3) | 0.965 |
| Alkaline phosphatase, IU/L | 263.5 (43, 1366) | 300.5 (146, 1026) | 0.181 | 302 (75, 909) | 0.306 | 291 (43, 1366) | 0.336 |
| GGT, IU/L | 89 (11, 595) | 87 (31, 516) | 0.398 | 92 (14, 370) | 0.868 | 95 (11, 516) | 0.965 |
| WBC, ×10³/µL | 6.7 (0.9, 19.7) | 5.6 (1.6, 15.1) | 0.231 | 6.9 (0.9, 15.1) | 0.650 | 6.6 (0.9, 15.6) | 0.965 |
| Hemoglobin, g/dL | 12.4 (7.3, 16.4) | 12.0 (7.3, 16.4) | 0.398 | 12.2 (8.6, 13) | 0.650 | 12.5 (7.3, 15.2) | 0.965 |
| Hematocrit, % | 36.3 (12.2, 50.7) | 34.9 (20.4, 50.7) | 0.390 | 36.1 (12.2, 44.6) | 0.589 | 36.5 (12.2, 46.7) | 0.534 |
| Platelet count, ×10³/µL | 240 (37, 611) | 187 (38, 480) | 0.046 | 249 (37, 554) | 0.722 | 228 (37, 480) | 0.336 |
| Prothrombin time, s | 14.6 (10.3, 46.0) | 16.1 (11.5, 46.0) | 0.039 | 14.7 (11.0, 46.0) | 0.650 | 14.7 (10.3, 46.0) | 0.336 |
| INR | 1.2 (0.9, 5.0) | 1.5 (1.1, 5.0) | <0.001 | 1.2 (1.0, 5.0) | 0.589 | 1.2 (0.9, 5.0) | 0.315 |
| Immunoglobulin G, mg/dL | 1810 (356, 6360) | 1840 (356, 4660) | 0.956 | 1839.5 (643, 5170) | 0.733 | 1900 (560, 6360) | 0.336 |
| APRI | 4.4 (0.1, 49.2) | 7.6 (0.6, 37.5) | 0.153 | 4.3 (0.1, 40.4) | 0.650 | 5.6 (0.2, 40.4) | 0.534 |
| FIB-4 | 1.0 (0.1, 8.6) | 2.1 (0.1, 8.6) | 0.039 | 0.9 (0.1, 8.14) | 0.650 | 1.2 (0.1, 8.6) | 0.534 |
| MELD | 17 (6, 30) | 18 (10, 30) | 0.180 | 18 (8, 25) | 0.050 | 17 (6, 29) | 0.534 |
| PELD | 6 (6, 29) | 6 (6, 22) | 0.803 | 6 (6, 25) | 0.722 | 6 (6, 25) | 1.000 |

**Supplemental Table 1.** Baseline demographic, clinical and laboratory characxteristics of children with AIH or ASC in the A-LiNK cohort, overall and by outcome. Values are median (range) for continuous variables and n (%) for categorical variables. Percentages are calculated among patients with available data. FDR values are reported comparison between subjects with "liver events vs. no-liver events", "steroid complications vs. no steroid complications" and "treatment resistance vs. no treatment resistance"

Abbreviations: AIH, autoimmune hepatitis; ALT, alanine aminotransferase; APRI, AST-to-platelet ratio index; ASC, autoimmune sclerosing cholangitis; AST, aspartate aminotransferase; BMI, body mass index; BP, blood pressure; FDR, false discovery rate; FIB-4, Fibrosis-4 index; GGT, gamma-glutamyl transferase; INR, international normalized ratio; IV, intravenous; MELD, Model for End-Stage Liver Disease; PELD, Pediatric End-Stage Liver Disease; WBC, white blood cell count.

| **Marker** | **Baseline, ρ (p)** | **Month 6, ρ (p)** | **Month 12, ρ (p)** |
| --- | --- | --- | --- |
| Total protein | 0.73 (<0.001) | 0.52 (<0.001) | 0.55 (<0.001) |
| Globulin | 0.85 (<0.001) | 0.67 (<0.001) | 0.68 (<0.001) |
| Globulin-to-albumin ratio | 0.71 (<0.001) | 0.56 (<0.001) | 0.68 (<0.001) |

**Supplemental Table 2.** Spearman correlations of serum total protein, globulin, and globulin-to-albumin ratio with serum IgG at diagnosis and at 6 and 12 months after diagnosis

*ρ, Spearman’s rank correlation coefficient. Globulin was calculated as total protein minus albumin.*

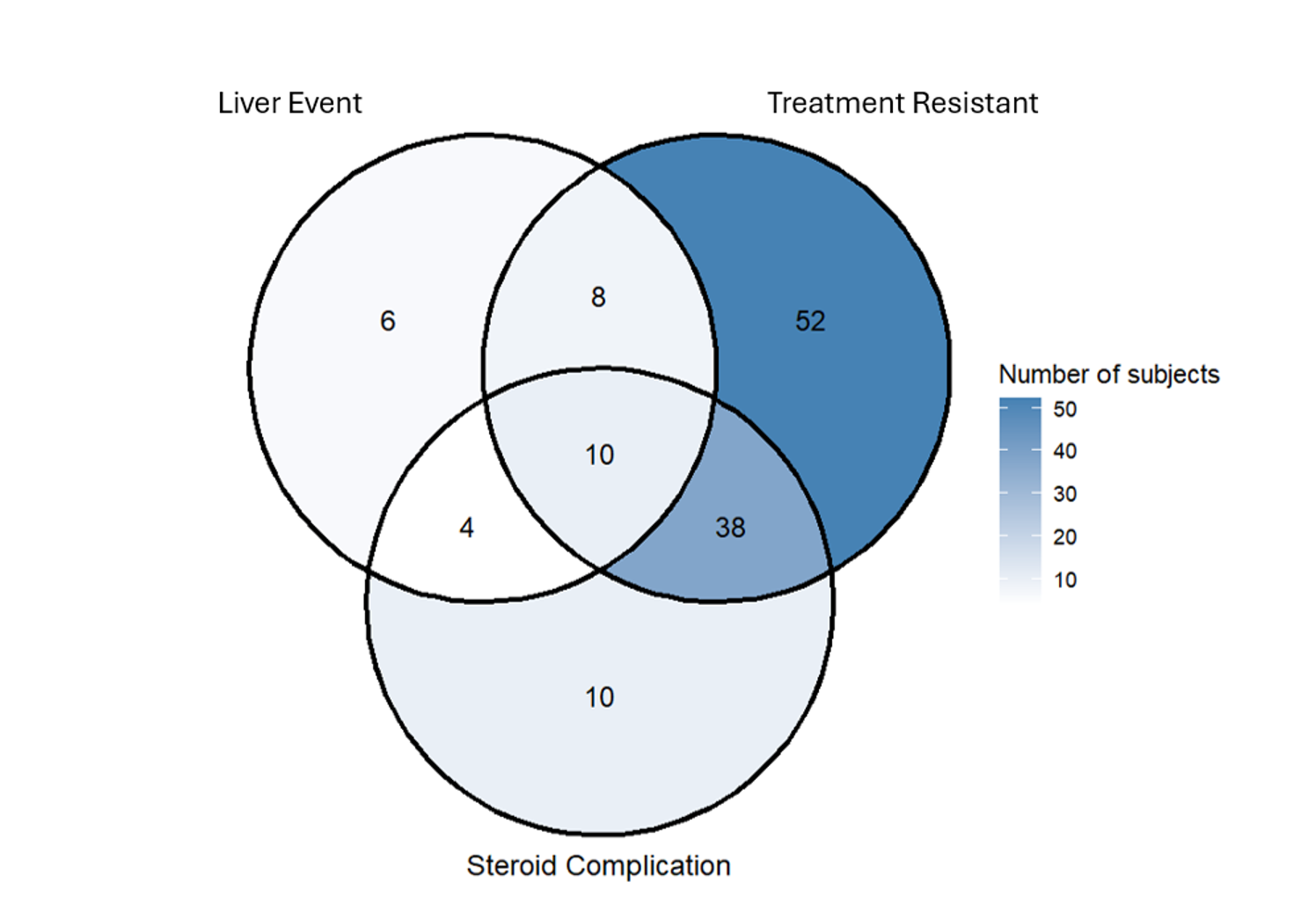

**Supplemental Figure 1:** Venn diagram illustrating the overlap between patients who experienced liver events, steroid-related complications, and treatment resistance during follow-up. The numbers within each region represent the number of individuals experiencing each outcome alone or in combination. Patients may contribute to more than one outcome category; therefore, the total across all regions exceeds the number of unique patients.

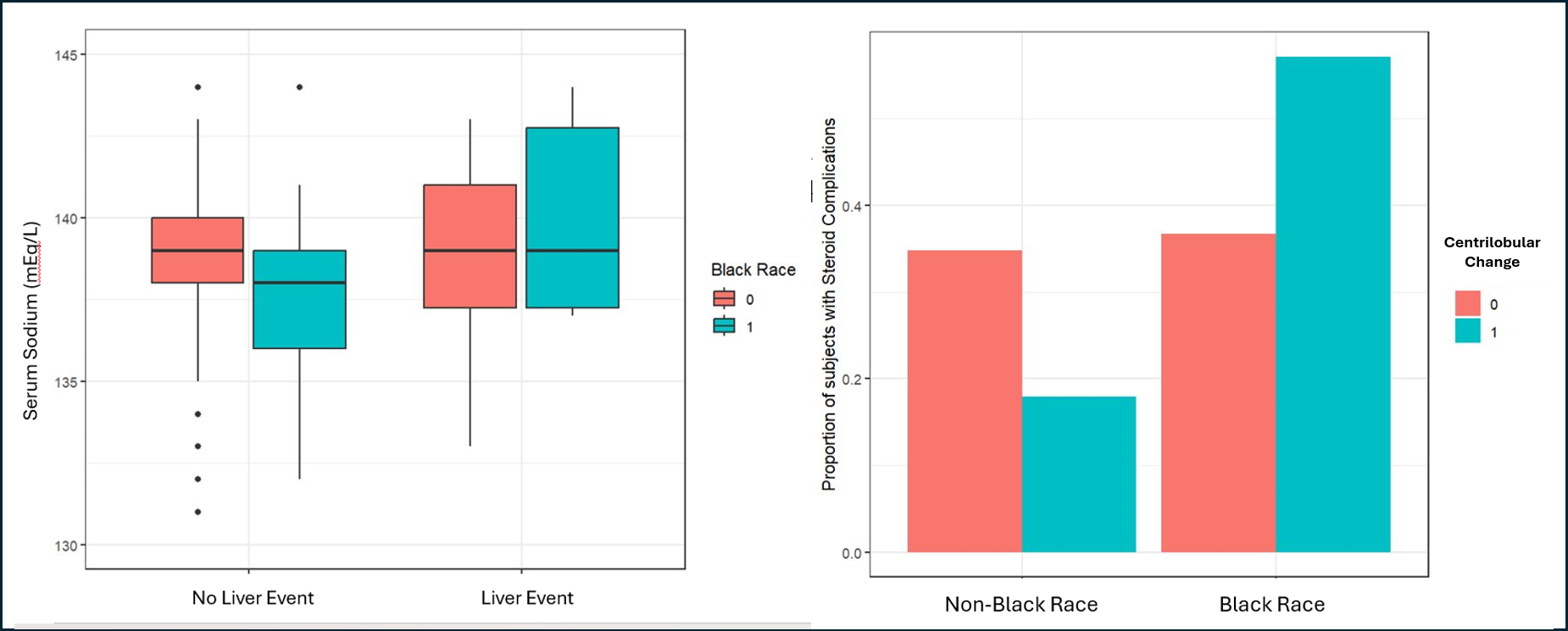

**Supplemental Figure 2:** A) Demonstrating a negative interaction between serum sodium at diagnosis and race. Black patients with higher sodium levels were more likely to experience a liver event than Black subjects with lower sodium levels (p=0.02). In this figure, code 0 (or pink bar)= No Liver event, and code 1(or blue bar) = Liver event; B) Black subjects with centrilobular changes noted on diagnostic liver biopsy had higher rates of steroid complications than non-black subjects and black subjects without centrilobular changes (p=0.05). In this figure, code 0 (or pink bar)= No centrilobular change, and code 1(or blue bar) = centrilobular change.
